# Practice heterogeneity accompanying the rising use of proton therapy for paediatric patients: a nationwide study in France, 2006-2021

**DOI:** 10.64898/2026.12.15.26370119

**Authors:** Boris Schwartz, Claire Poulalhon, Emmanuel Desandes, Claire Alapetite, Jordan Bouter, Christelle Dufour, Brice Fresneau, William Gehin, Sylvie Helfre, Emmanuel Jouglar, Valentine Martin, Gwenn Menvielle, Véronique Minard-Colin, Fernand Missohou, Jeanne Riverain, Noura Sellami, Nicolas Simon, Lucie Vignon, Juliette Thariat, Diana Mitrea, Neige Journy

## Abstract

**Background:** Proton beam therapy (PBT) can spare normal tissues better than photon radiotherapy (XRT) and is prioritised for children. While three PBT facilities are currently operating in France, this cross-sectional study investigates factors associated with PBT use in children and adolescents and practice heterogeneity across centres.

**Methods:** From the national childhood cancer registry, we included all individuals (7,413 cancer cases) diagnosed with a neoplasm before age 18 years in 2006–2021 and treated with external beam radiotherapy (excluding total body irradiation). Residential deprivation index and distance from home to the closest PBT facility were used to assess socioeconomic and geographical disparities. Generalized estimating equations models estimated adjusted odds-ratios (OR_a_) of receiving PBT *versus* XRT, according to clinical, geographical, socioeconomic and organisational factors. Random-intercept models estimated inter-centre heterogeneity.

**Findings:** PBT frequency increased from 1.4% of cases in 2006 to 28.2% in 2021. Craniopharyngioma, medulloblastoma, ependymoma, low-grade glioma, and rhabdomyosarcoma represented 65% of treated cases. In 56% of cases, care was initiated in a centre with no PBT on site, and no agreement with a PBT facility for access or referral. Care initiation in a PBT facility [OR_a_ = 5.08 (95%CI: 3.94-6.55)] and residing within 20 km of a PBT facility [OR_a_ = 3.07 (2.23-4.22)] were associated with a higher PBT use probability. PBT frequency was lower among patients living in the most deprived areas [OR_a_ *versus* the least deprived areas = 0.69 (0.55 -0.87)], with no change over time and no effect modification by the distance between patient’s home and PBT facility. Adjusting for individual-level variables, the intra-class correlation coefficient across initial care centres was 21.0% (13.2-28.6%) and little explained by measured organisational factors.

**Interpretation:** PBT accessibility improved over time and the range of clinical indications expanded. This was accompanied by geographical and socioeconomic disparities, and practice heterogeneity across referral centres.

**Ethics:** Ethical approval was granted by the national data protection agency [CNIL] under number 900183.

**RESEARCH IN CONTEXT:** *Evidence before this study:* Proton beam therapy (PBT) can reduce doses to normal tissues compared with photon radiotherapy (XRT) and may therefore reduce the risk of treatment-related toxicities. Because late effects of radiotherapy can have a substantial and lifelong impact on children and adolescents, paediatric patients are often prioritized for access to PBT, despite its higher cost (approximately two to three times that of advanced XRT). However, clinical evidence that PBT reduces late effects compared with XRT remains limited, in part because follow-up is often short, and referral recommendations remain inconsistent for many indications. We searched PubMed for articles published up to Nov 23, 2026, to identify studies describing characteristics of paediatric patients referred to PBT in routine clinical practice. Search terms covered practice, use, and referral patterns in children and adolescents, in observational or registry-based studies. We excluded publications reporting recommendations (rather than actual practice based on individual patient data, as well as clinical trials and single-institution studies. We identified nine eligible studies. One study described the clinical characteristics of paediatric patients treated with PBT in 2016 across 40 centres in 11 countries in North America, Europe, and Asia. Its scope was limited to a single year and a restricted set of clinical factors, mainly cancer type and age. The other eight articles described paediatric PBT use in North America. Four compared paediatric patients treated with PBT with those treated with XRT using data from the U.S. National Cancer Database for 2004-2013 which captures approximately 75% of cancers diagnosed in the United States. These articles reported socioeconomic and geographical disparities in PBT use and health insurance arrangements influenced access. However, they did not investigate referral patterns. We found no studies reporting data from countries outside the United States.

*Added value of this study:* In this nationwide observational study, we analysed data for all children and adolescents who received external-beam radiotherapy in France over a 16-year period (2006–2021). France has a universal health insurance system that provides full reimbursement of medical expenses for cancer patients, national recommendations that prioritize paediatric patients for PBT, regional and national structures coordinating paediatric cancer care and referrals to specialised services. In this context, we expected socioeconomic and, to some extent, geographical inequalities in PBT access to be limited. Instead, we found that, even such a context, the increase in PBT use was accompanied by substantial socioeconomic and geographical disparities, which did not diminish over time despite the opening of additional PBT centres. Patients living in the most deprived areas and those living farther from a PBT centre (except in overseas departments) were less likely to receive PBT. Importantly, we also identified marked variation in PBT use across initial care (referral) centres, regardless of the clinical indication and patient’s age. This between-centre variation persisted after adjustment for measured clinical, geographical, and socioeconomic characteristics, and was only partly accounted for by organizational factors. These findings suggest that differences in referral practices may contribute to variation in access, potentially reflecting differences in clinicians’ preferences in a context where high-level evidence of PBT superiority over XRT remains unavailable for most indications. Notably, the association between socioeconomic deprivation and PBT use was not observed among patients whose care was initiated at a PBT facility.

*Implications of all the available evidence:* Variation in PBT use across initial care (referral) centres should not, in itself, be interpreted as evidence of inappropriate care. In the absence of high-level evidence that PBT is superior to XRT for most indications, lower referral rates may reflect legitimate clinical judgement as well as barriers to equitable access. Further evidence is needed to establish whether, and in which clinical situations, PBT reduces treatment-related toxicities compared with XRT. Such evidence is essential to support harmonised, evidence-based referral recommendations and to promote equitable access while ensuring the efficient use of financial and healthcare resources. Taken together, the available evidence and our findings also point to the importance of organisational measures to reduce access inequalities. These include harmonising referral pathways, systematically documenting PBT eligibility and referral decisions, ensuring that travel and accommodation support makes treatment away from home feasible for families, and possibly reducing the distance to treatment location. These measures are particularly important for a resource-intensive treatment such as PBT, for which access depends not only on clinical indications but also on the organisation of care and the practical ability to travel.

## INTRODUCTION

Radiotherapy is a key component of multimodal treatment for children and adolescents with cancer, with approximately one-third of paediatric patients receiving it^1^. While overall five-year survival rates exceed 80% in Europe^2^, the burden of late sequelae is considerable among paediatric patients^3^, and reducing this burden is a major challenge in contemporary radiotherapy. Proton Beam Therapy (PBT) is now considered one of the most advanced forms of radiotherapy^4^, potentially reducing normal tissue irradiation^5,6^. Paediatric patients, who are particularly likely to develop late cancer-treatment toxicities, are prioritized for PBT access. The number of irradiated patients has considerably increased over the last two decades: 2,000–2,500 paediatric patients were irradiated with protons worldwide in 2016, twice as many as in 2012^5^. Yet, only 1% of the total number of patients receiving radiotherapy are treated with protons^4^.

Overall, paediatric clinical data have shown similar tumour control rates and, in some cases, reduced rates of acute toxicities with PBT as compared to intensity-modulated photon therapy^6^. However, despite theoretical advantages, clinical evidence showing PBT superiority over photons in also reducing late effect risks is still limited. The main exceptions are craniopharyngioma, medulloblastoma and low-grade glioma for which PBT was associated with lower rates of neurocognitive, visual, endocrine, hearing toxicities in observational studies with non-systematic follow-up^7–10^, or single-arm trials^11,12^. Defining the most relevant indications for PBT thus remains a critical task.

We are facing two challenges. First, we should guarantee equitable access to most advanced radiotherapy techniques, including PBT, especially for young patients. Second, while resources are limited, PBT should be prioritized for patients who would benefit most from this technique. Referral criteria vary across countries. In France, where 800 children and adolescents are treated annually with radiotherapy^13^, any paediatric patient is eligible for reimbursement by the national health insurance scheme^14^. The decision to refer a patient for PBT is at the discretion of radiation oncologists, in consultation with other medical specialists and patients’ caregivers^13^. Currently, among a total of fifteen paediatric radiotherapy centres, three offer PBT, and five others have a bilateral agreement with a PBT centre for direct access or facilitated referral.

In this paper, we explore which factors were associated with PBT use in paediatrics over a period of sixteen years, and examine practice variability across the country.

## METHODS

### Data source and study participants

We included all children and adolescents diagnosed with a neoplasm in France between 2006 and 2021, who were treated with external beam radiotherapy, excluding total body irradiation (which is not eligible for PBT).

Data were collected through the national childhood cancer registry, which coverage has expanded over time, in terms of age (until 2011, only diagnoses before age 15 were registered; registration was then extended up to age 18) and geographic areas (including overseas departments since 2011), and is virtually complete for all French residents^18^. The three PBT centres currently operating in France successively started treating paediatric patients (for non-ocular tumours) in 2007 (Orsay), 2016 (Nice), and 2018 (Caen).

### Definitions

We evaluated the proportion of cases (i.e. primary cancer diagnoses) who received PBT in the course of their treatment (initial treatment or treatment of relapse/progression). We assessed spatio-temporal patterns of PBT use by estimating this proportion according to the year of diagnosis and patient residence’s department at the time of diagnosis. In univariate and multivariate analyses, we estimated odds-ratios (ORs) of receiving PBT (in addition, or not, to photons or electrons, hereafter referred to as XRT) versus XRT only, according to factors selected a priori. These factors included: sex, age and year of diagnosis, tumour type, metastases at diagnosis, chemotherapy, surgery, treatment line, Euclidean distance from patients’ residence at diagnosis to the closest PBT centre, and French residential deprivation index (Fdep). Tumour type was classified according to the fifth edition of the WHO Classification of Tumours of the Central Nervous System, and the third version of the International Classification of Childhood Cancer (ICCC-3)^20^. The Fdep index was calculated using national population census data, at the “IRIS” level, a small geographical unit corresponding to relatively homogenous housing blocks of 1,800-5,000 inhabitants or smaller municipalities^15^. Fdep data were unavailable for overseas departments. We also considered organizational factors: whether care was initiated in an interregional Referral Hospital Network (in French: *“Organisation hospitalière Interrégionale de Recours en oncologie pédiatrique – OIR”*) where a PBT facility was located at the time of diagnosis, and whether the initial care centre provided PBT on-site, or had a bilateral agreement with a PBT facility for direct access or facilitated referral.

### Statistical analysis

Since each case can receive several treatment lines, generalized estimating equations with a binomial distribution and an exchangeable correlation matrix were used to account for within-case correlation between repeated observations over time (RStudio, geepack package). Quantitative variables were modelled as linear terms or restricted cubic splines, depending on what best fitted the data, or were categorised. Missing data were grouped into an “unknown” category, where applicable. To investigate temporal variations, we tested interaction terms with calendar year of diagnosis, and estimated marginal predicted probabilities of PBT use in 2006, 2016 and 2021. We also evaluated interactions between residential deprivation and distance to the closest PBT facility.

Sum contrasts were used in some instances (e.g. cancer type) to compare group effects to the overall mean effect in the total population (rather than to a reference category). To assess inter-centre heterogeneity (i.e., whether PBT use varied across the 35 initial care centres), we estimated the intraclass correlation coefficients (ICCs) reflecting the proportion of the total variability of PBT use attributable to inter-centres differences, in random-intercept logistic models unadjusted or adjusted for individual- and centre-level variables (RStudio, lme4 and performance packages). We computed 95% confidence intervals (Cis) using parametric bootstrap.

### Role of the funding source

The funders had no role in study design, data collection, data analysis, data interpretation, and writing of the report.

## RESULTS

### Description of paediatric patients treated with PBT

Among 7,413 cases treated with external beam radiotherapy (including 44 subsequent cancer diagnoses) between 2006 and 2021, 878 (11.8%) received PBT. Among Central Nervous System (CNS) tumour cases treated with PBT (71.8%), the main diagnoses were craniopharyngioma, medulloblastoma and ependymoma (Table 1). Rhabdomyosarcoma (outside limbs) cases were predominant (42.5%) among non-CNS tumours treated with PBT. PBT was mainly given for non-metastatic tumours (90% of cases), and as part of the initial treatment (71%). Care was initiated in a centre with no PBT facility on-site, and no agreement for access or referral, in more than half (56%) of cases, and in an OIR with no PBT centre in 40% of cases. Eighty-nine percent of patients resided more than 20 km away from the PBT facility at the time of diagnosis, and 23% lived in one of the most deprived areas.

**Table 1.** Characteristics of paediatric neoplasms diagnosed in the period 2006-2021 which were treated or not with proton beam therapy (PBT)

|  |  | **PBT** |  | **No PBT** |  |
|  |  | **N** | **(%)** | **N** | **(%)** |
|---|---|---|---|---|---|
| Total |  | 878 | (100) | 6535 | (100) |
| Sex | Male | 490 | (56) | 3697 | (57) |
|  | Female | 388 | (44) | 2838 | (43) |
| Age at diagnosis, in years* | 0-4 | 212 | (24) | 1453 | (22) |
|  | 4-8 | 234 | (27) | 1560 | (24) |
|  | 8-13 | 249 | (28) | 1690 | (26) |
|  | 13 and more | 183 | (21) | 1832 | (28) |
| Year of diagnosis | 2006-2010 | 79 | (9) | 1854 | (28) |
|  | 2011-2015 | 233 | (27) | 2307 | (35) |
|  | 2016-2021 | 566 | (64) | 2364 | (36) |
| Cancer type | CNS tumours: Ependymomas | 108 | (12) | 297 | (5) |
|  | CNS tumours: Medulloblastomas | 126 | (14) | 676 | (10) |
|  | CNS tumours: Craniopharyngiomas | 173 | (20) | 40 | (1) |
|  | CNS tumours: Others | 146 | (17) | 448 | (7) |
|  | CNS tumours: Glioma | 77 | (9) | 1020 | (16) |
|  | High grade glioma | 12 | (1) | 649 | (10) |
|  | Low grade glioma | 60 | (7) | 171 | (3) |
|  | Unknown grade glioma | 6 | (1) | 200 | (3) |
|  | Ewing sarcoma (except limbs) | 33 | (4) | 315 | (5) |
|  | Other malignant bone tumours | 31 | (4) | 266 | (4) |
|  | Rhabdomyosarcomas (except limbs) | 105 | (12) | 433 | (7) |
|  | Other malignant soft-tissue tumours and extraosseous sarcomas | 21 | (3) | 491 | (8) |
|  | Lymphoma | 8 | (1) | 756 | (12) |
|  | Other tumours** | 49 | (6) | 1793 | (27) |
| Metastases at the time of diagnosis | No | 793 | (90) | 4876 | (75) |
|  | Yes | 85 | (10) | 1659 | (25) |
| Surgery as part of initial or subsequent treatment | No | 187 | (21) | 2310 | (35) |
|  | Yes | 691 | (79) | 4225 | (65) |
| Chemotherapy as part of initial or subsequent treatment | No | 347 | (40) | 797 | (12) |
|  | Yes | 531 | (60) | 5738 | (88) |
| Treatment line for EBRT | Initial | 620 | (71) | 4805 | (74) |
|  | Relapse | 64 | (7) | 243 | (4) |
|  | Refractory | 72 | (8) | 711 | (11) |
|  | Unknown | 122 | (14) | 776 | (12) |
| Care initiation in a Interregional Referral Hospital Network for Pediatric Oncology where a PBT centre is located | No | 351 | (40) | 4489 | (69) |
|  | Yes | 527 | (60) | 2046 | (31) |
| Initial Care Centre | Having a PBT facility on-site | 219 | (25) | 498 | (8) |
|  | Having an agreement for direct access of, or patient transfer to an external PBT facility | 167 | (19) | 947 | (14) |
|  | No PBT facility on-site, or agreement for direct access or patient transfer | 492 | (56) | 5090 | (78) |
| Deprivation index of the patient’s place of residence at the time of diagnosis | Tertile 1 (less deprived) | 304 | *(35)* | 1834 | *(28)* |
|  | Tertile 2 | 314 | *(36)* | 2551 | *(39)* |
|  | Tertile 3 (most deprived) | 201 | *(23)* | 1925 | *(29)* |
|  | Unknown | 59 | *(7)* | 225 | *(3)* |
| Distance from home to the PBT centre, in km | Less than 20 | 93 | *(11)* | 369 | *(6)* |
|  | 20 to less than 200 | 400 | *(46)* | 2479 | *(38)* |
|  | More than 200 | 326 | *(37)* | 3465 | *(53)* |
|  | Overseas | 39 | *(4)* | 118 | *(2)* |
|  | Unknown | 20 | *(2)* | 104 | *(2)* |

\*all cases diagnosed before the age of 15 years were registered in the overall study period (2006-2021), while cases diagnosed at the age of 15 to <18 years were registered only since 2011. \*\*Including 6 cases of retinoblastoma

### Spatio-temporal evolution of PBT use

The proportion of cases treated with PBT increased over time, from 1.4% in 2006 to 28.2% in 2021 (Figure 1). This increase was observed across all cancer types, except craniopharyngioma for which the proportion of cases receiving PBT was already high (79.2%) in 2006-2014, and then remained at similar levels in later years (Table 2; Suppl. Figure 1). For ependymoma, medulloblastoma, and low-grade glioma, which are other main indications for PBT use, 30%-40% of cases receiving PBT in 2018-2021. The age distribution remained similar over time as was this of relapsing/refractory diseases treated, but the proportion of metastatic tumours at diagnosis treated with PBT increased (0.7% in 2006-2014, 5.0% in 2015-2017, and 11.7% in 2018-2021). The frequency of PBT use varied across patients’ residential departments, even during the most recent years. In 2018 – 2021, this frequency exceeded 30% in 17 departments, while it was less than 10% in 22 others (Figure 2). It also varied across the OIRs. In OIRS where a PBT centre was located, 20.5% of cases received PBT compared with 7.3% in those with no PBT centre.

**Figure 1.**
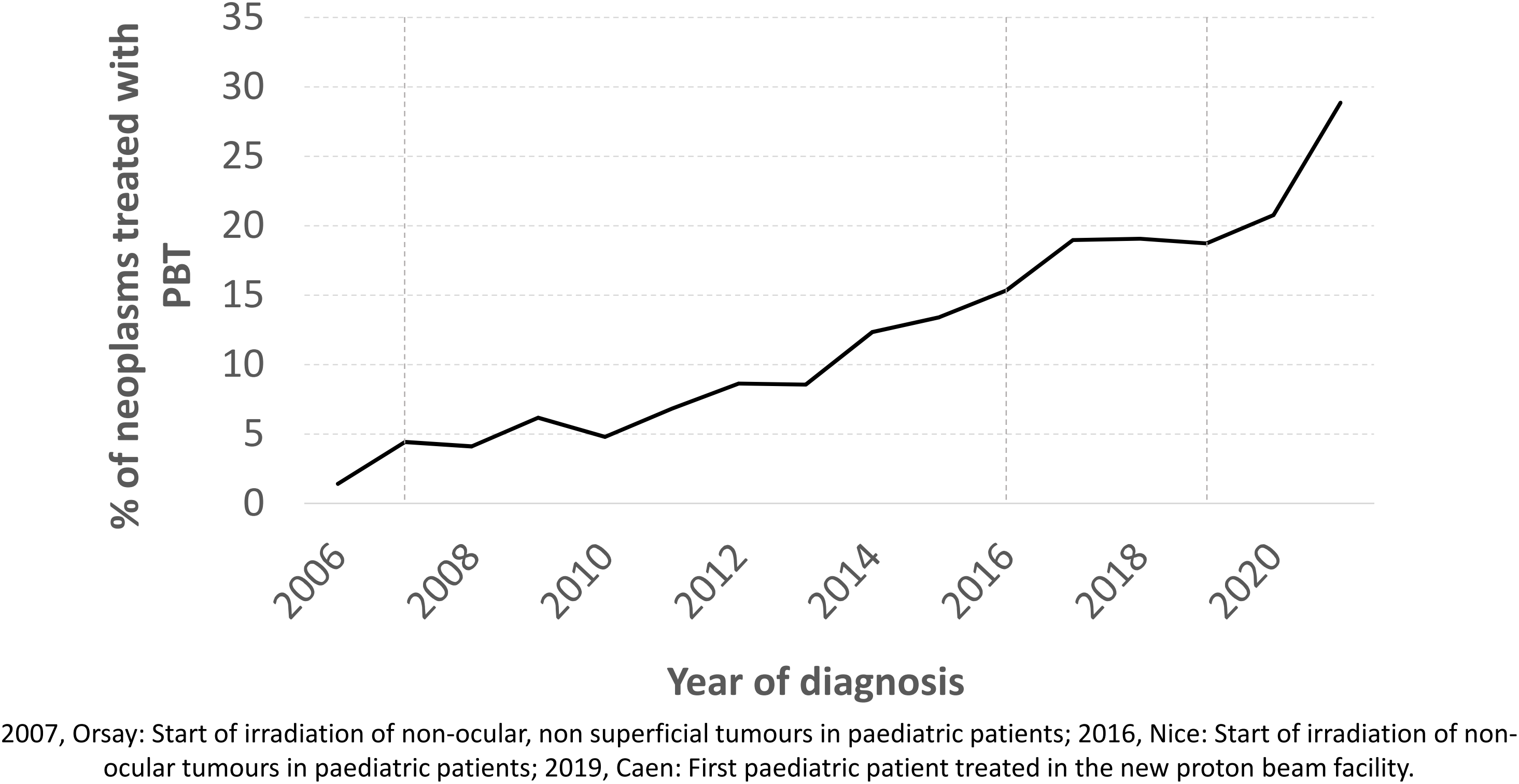
Proportion of paediatric neoplasms treated with proton beam therapy (PBT) among all cases receiving external beam radiotherapy (excluding total body irradiation) in France, 2006-2021.

**Figure 2:**
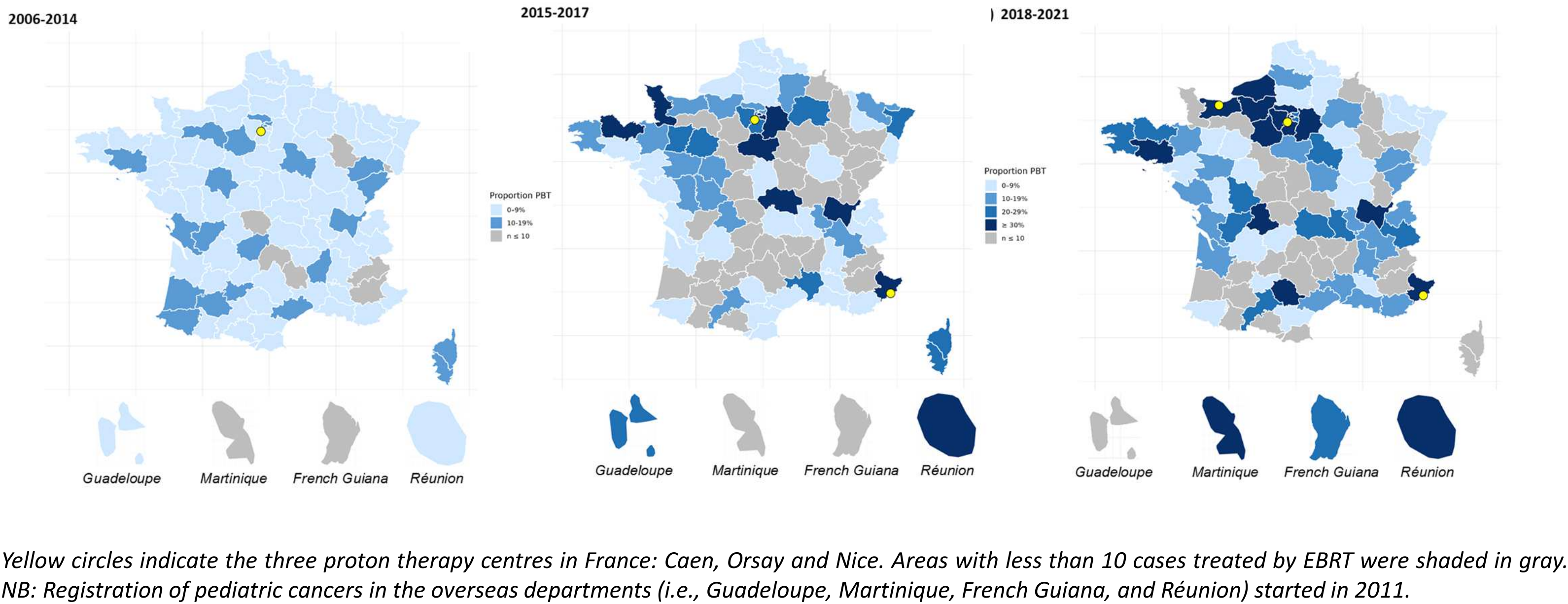
Proportion of paediatric neoplasms treated with PBT according to patients’ department of residence at the time of cancer diagnosis over three time periods: 2006-2014,2015-2017, 2018-2021

**Table 2:** Numbers and proportions of pediatric patients treated with proton beam therapy (PBT) for main clinical indications for PBT use in pediatrics currently considered in France.

|  | **2006-2014** |  | **2015-2017** |  | **2018-2021** |  |
|  | No. cases treated with PBT | % among all receiving EBRT | No. cases treated with PBT | % among all receiving EBRT | No. cases treated with PBT | % among all receiving EBRT |
|---|---|---|---|---|---|---|
| **PBT indicated, when available** |  |  |  |  |  |  |
| Ependymomas* | 29 | 13·8 | 32 | 36·0 | 47 | 44·3 |
| Medulloblastomas* | 13 | 3·3 | 31 | 16·1 | 82 | 37·6 |
| Craniopharyngiomas | 76 | 79·2 | 45 | 91·8 | 52 | 76·5 |
| Glioma, low grade | 31 | 20·2 | 17 | 41·5 | 12 | 32·4 |
| CNS germinoma | 17 | 18·5 | 10 | 38·5 | 23 | 37·7 |
| **PBT indicated in certain clinical circumstances, when available** |  |  |  |  |  |  |
| Ewing sarcoma, except limbs | 6 | 3·6 | 14 | 15·6 | 13 | 14·0 |
| Rhabdomyosarcomas, except limbs | 28 | 10·0 | 33 | 28·9 | 44 | 30·8 |

\*Level II-evidence of some toxicity reduction according to the 2026 PROS report<sup>13</sup>

### Clinical factors related to PBT use

Younger patients had a higher likelihood of receiving PBT versus XRT only [adjusted OR (OR_a_) = 0.95 (95%CI: 0.92-0.97) per year of age] (Table 3). The association with age remained constant over time (p-value for interaction with time = 0.48, Table 4). In both univariate and multivariate analyses, the likelihood of receiving PBT was higher for ependymoma [OR_a_ versus “mean effect” = 2.22 (95%CI: 1.74-2.82)], medulloblastoma [OR_a_ = 1.58 (95%CI: 1.27-1.97)], craniopharyngioma [OR_a_ = 51.24 (95%CI: 32.95-79.67)], low-grade glioma [OR_a_ = 3.68 (95%CI: 2.61-5.18)] and rhabdomyosarcoma [OR_a_ = 2.11 (95%CI: 1.64-2.70)] (Table 3). PBT use likelihood increased markedly over time for medulloblastoma, from 0.6% in 2006 to 49.6% in 2021 (p-value for interaction with time < 0.001, Table 4; Suppl. Figure 2). The probability of receiving PBT was lower for metastatic tumours at diagnosis [OR_a_ = 0.34 (95%CI: 0.26-0.43), Table 3], even though the probability of PBT use for metastatic tumours increased significantly over time (p-value for interaction with time < 0.001, Table 4; Suppl. Figure 2). The likelihood of receiving PBT was higher for resected tumours, but lower for patients treated with chemotherapy (Table 3). In multivariate analysis, PBT was more likely to be used as a first-line treatment than for treatment of relapsing or refractory diseases (Table 3). In the most recent years, there was a borderline-significant trend towards increasing use of PBT as a first-line treatment (p-value for interaction with time = 0.06, Table 4).

**Table 3.** Non-adjusted and adjusted odds-ratios (ORs) and 95% confidence intervals (95%CI) for the associations between clinical, geographical and socioeconomic factors with the probability of receiving proton beam therapy (PBT, alone or in addition to photons or electrons) versus no PBT.

| **Factors** | **Modalities** | **Univariate analysis** |  | **Multivariate analysis** |  |
|  |  | **OR** | **95% CI** | **OR** | **95% CI** |
|---|---|---|---|---|---|
| Sex (ref: Males) | Females | 1·03 | (0·90-1·18) | NE |  |
| Age at diagnosis, in year | *Continuous variable (by 1-year increment)* | 0·97 | (0·96-0·99) | 0·95 | (0·92-0·97) |
| Year of diagnosis, in year | *Continuous variable (by 1-year increment)* | 1·18 | (1·16-1·20) | 1·23 | (1·21-1·26) |
| Cancer type (ref: mean effect) | *CNS tumours* |  |  |  |  |
|  | Ependymomas | 2·85 | (2·28-3·55) | 2·22 | (1·74-2·82) |
|  | Medulloblastomas | 1·55 | (1·26-1·91) | 1·58 | (1·27-1·97) |
|  | Craniopharyngiomas | 36·24 | (26·11-50·31) | 51·24 | (32·95-79·67) |
|  | Others | 2·74 | (2·24-3·35) | 2·54 | (2·04-3·16) |
|  | High grade glioma | 0·20 | (0·13-0·32) | 0·13 | (0·08-0·21) |
|  | Low grade glioma | 3·03 | (2·26-4·06) | 3·68 | (2·61-5·18) |
|  | Unknown grade glioma | 0·23 | (0·11-0·47) | 0·21 | (0·10-0·44) |
|  | *Non-CNS tumours* |  |  |  |  |
|  | Ewing sarcoma (except limbs) | 0·86 | (0·61-1·20) | 1·02 | (0·71-1·48) |
|  | Other malignant bone tumours | 0·92 | (0·64-1·32) | 1·10 | (0·75-1·63) |
|  | Rhabdomyosarcomas (except limbs) | 2·09 | (1·68-2·61) | 2·11 | (1·64-2·70) |
|  | Other malignant soft-tissue tumours and extraosseous sarcomas | 0·37 | (0·25-0·55) | 0·32 | (0·21-0·48) |
|  | Lymphoma | 0·11 | (0·07-0·20) | 0·13 | (0·07-0·22) |
|  | Other tumours | 0·23 | (0·18-0·30) | 0·22 | (0·16-0·31) |
| Metastases (ref: No) | Yes | 0·30 | (0·24-0·37) | 0·34 | (0·26-0·43) |
| Surgery (ref: No)* | Yes | 1·98 | (1·68-2·34) | NE |  |
| Chemotherapy (ref: No)* | Yes | 0·21 | (0·18-0·25) | NE |  |
| Treatment line for EBRT (ref: Initial) | Relapse | 0·70 | (0·57-0·86) | 0·62 | (0·48-0·80) |
|  | Refractory | 1·52 | (1·18-1·97) | 0·71 | (0·49-1·05) |
|  | Unknown | 1·25 | (1·06-1·47) | 0·95 | (0·78-1·16) |
| Deprivation index of the patient’s place of residence at the time of diagnosis (ref: Tier 1, less deprived) | Tertile 2 | 0·75 | (0·64-0·89) | 0·90 | (0.73-1.11) |
|  | Tertile 3 (most deprived) | 0·65 | (0·54-0·78) | 0·69 | (0.55-0.87) |
|  | Unknown | 1·63 | (1·20-2·21) | NE |  |
| Care initiation in an Interregional Referral Hospital Network for Pediatric Oncology where a PBT centre is located (ref: No)** |  | 3·14 | (2·73-3·61) | 3·17 | (2·64-3·78) |
| Initial Care Centre (ref: no PBT facility on-site or agreement)** | Having a PBT facility on-site | 4·08 | (3·42-4·86) | 5·08 | (3·94-6·55) |
|  | Having an agreement for direct access of, or patient transfer to an external PBT facility | 1·56 | (1·30-1·87) | 1·56 | (1·25-1·95) |
| Distance from home to the closest PBT facility (ref: >200), in km** | Less than 20 | 2·70 | (2·09-3·47) | 3·07 | (2·23-4·22) |
|  | 20 to less than 200 | 2·74 | (1·50-2·03) | 2·05 | (1·70-2·46) |
|  | Overseas | 3·79 | (2·63-5·45) | NE |  |
|  | Unknown | 1·92 | (1·18-3·14) | Not estimable |  |

NE: not estimated. The multivariate analysis includes factors which are statistically associated with PBT in univariate analyses, and not strongly correlated with the other ones. \*Not included in the multivariate model due to collinearity with primary cancer type \*\* Covariates included separately in the multivariate analysis due to multicollinearity

**Table 4.** Mean predicted probabilities and 95% confidence intervals of receiving proton beam therapy (PBT, alone or in addition to photons or electrons) *versus* no PBT, according to the year of diagnosis.

| **Factors** | **Modalities** | **Year of diagnosis** |  |  | **p-value for interaction with year of diagnosis\*** |
|  |  | **2006** | **2016** | **2021** |  |
|---|---|---|---|---|---|
| Age at diagnosis | 5 years old | 2·4 (1·8-3·3) | 12·8 (11·5-14·2) | 25·7 (22·2-29·5) | 0·48 |
|  | 10 years old | 2·9 (2·1-3·8) | 12·7 (11·5-14·1) | 24·0 (20·8-27·5) |  |
|  | 15 years old | 2·8 (1·7-4·5) | 10·6 (9·3-12·0) | 19·1 (15·8-22·9) |  |
| Cancer type (ref: mean effect) | CNS tumours: Ependymomas | 3·6 (2·1-6·1) | 22·8 (19·3-26·9) | 44·3 (35·7-53·3) | <0·001 |
|  | CNS tumours: Medulloblastomas | 0·6 (0·3-1·6) | 16·4 (13·4-20·0) | 49·6 (41·5-57·7) |  |
|  | CNS tumours: Craniopharyngiomas | 77·7 (62·3-88·0) | 75·5 (68·4-81·5) | 74·4 (61·9-83·8) |  |
|  | CNS tumours: Others | 4·4 (2·7-6·9) | 25·4 (22·1-29·1) | 47·1 (40·0-54·4) |  |
|  | High grade glioma | 0·0 (0·0-1·3) | 1·1 (0·3-3·4) | 8·3 (3·9-16·6) |  |
|  | Low grade glioma | 9·6 (5·3-16·7) | 29·4 (22·7-37·2) | 44·7 (30·7-59·6) |  |
|  | Unknown grade glioma | 0·1 (0·0-1·0) | 2·8 (1·3-5·9) | 12·3 (4·1-31·4) |  |
|  | Ewing sarcoma (except limbs) | 1·8 (0·7-4·9) | 12·7 (9·2-17·4) | 28·1 (18·2-40·6) |  |
|  | Other malignant bone tumours | 2·7 (0·9-7·8) | 13·4 (9·5-18·4) | 26·0 (16·4-38·7) |  |
|  | Rhabdomyosarcomas (except limbs) | 4·9 (3·0-8·1) | 22·1 (18·6-26·2) | 39·2 (31·0-48·0) |  |
|  | Other malignant soft-tissue tumours and extraosseous sarcomas | 0·6 (0·1-2·9) | 4·5 (2·9-6·9) | 11·3 (6·3-19·3) |  |
|  | Lymphoma | 0·0 (0·0-0·2) | 0·8 (0·2-2·9) | 12·3 (6·1-23·4) |  |
|  | Other tumours | 0·2 (0·1-0·5) | 3·0 (2·2-4·1) | 10·6 (7·4-15·0) |  |
| Treatment line for EBRT | Initial treatment | 2·9 (2·3-3·5) | 13·9 (13·0-14·7) | 26·3 (24·2-28·6) | 0·06 |
|  | Relapse or refractory disease | 3·3 (2·5-4·4) | 12·0 (11·0-13·2) | 21·0 (18·2-24·1) |  |
| Metastases | No | 3·5 (2·9-4·2) | 14·9 (14·1-15·7) | 26·9 (24·8-29·2) | <0·001 |
|  | Yes | 0·3 (0·1-0·8) | 6·0 (4·7-7·4) | 19·5 (15·9-23·5) |  |
| Deprivation index of the patient’s place of residence at the time of diagnosis | Tertile 1 | 6·7 (5·9-7·6) | 17·4 (16·1-18·7) | 29·0 (25·9-32·3) | 0·88 |
|  | Tertile 2 | 6·6 (5·8-7·4) | 16·6 (15·5-17·7) | 27·5 (24·7-30·6) |  |
|  | Tertile 3 (most deprived) | 5·8 (5·0-6·6) | 14·5 (13·3-15·8) | 25·1 (21·7-28·8) |  |
| Care initiation in a Interregional Referral Hospital Network for Pediatric Oncology where a PBT centre is located | No | 2·0 (1·6-2·6) | 9·5 (8·7-10·4) | 18·7 (16·3-21·2) | 0·24 |
|  | Yes | 5·7 (4·5-7·1) | 19·3 (18·0-20·8) | 31·4 (28·7-34·3) |  |
| Initial Care Centre | Having a PBT facility on-site | 7·3 (5·1-10·4) | 27·3 (24·4-30·5) | 43·7 (37·9-49·7) | 0·25 |
|  | Having an agreement for direct access of, or patient transfer to an external PBT facility | 4·0 (2·7-5·9) | 13·8 (12·2-15·6) | 23·3 (19·9-27·2) |  |
|  | No PBT facility on-site, or agreement for direct access or patient transfer | 2·2 (1·8-2·8) | 11·3 (10·6-12·1) | 22·3 (20·1-24·6) |  |
| Distance from home to the PBT centre, in km** | Less than 20 | 2·2 (1·2-4·0) | 19·8 (16·6-23·5) | 42·0 (34·3-50·1) | <0·01 |
|  | 20 to less than 200 | 3·2 (2·5-4·1) | 15·3 (14·1-16·5) | 28·5 (25·5-31·6) |  |
|  | More than 200 | 2·4 (1·9-3·1) | 9·5 (8·7-10·4) | 17·4 (15·2-19·9) |  |

95%CI: 95% Confidence Interval, PBT: Proton Beam Therapy, CNS: Central Nervous System. **\***year of diagnosis is coded as a continuous variable. The models with interaction terms between factors and year of diagnosis are adjusted on: Sex, Deprivation index of the patient’s place of residence at the time of diagnosis, age at diagnosis, year of diagnosis, Cancer type, Metastases, Surgery, Chemotherapy, Treatment line and Distance from home to the PBT centre.
**\*\***Overseas excluded as registration of paediatric cancers in the overseas departments started in 2011.

### Geographical, socioeconomic and organizational factors

There were substantial geographical variations in the frequency of PBT use, even after adjusting for clinical factors (Table 3). Patients living far from a PBT centre (except those residing in overseas departments) had a lower probability of receiving PBT, as were those for whom care was initiated in a centre with no PBT facility on-site and no bilateral agreement with an external facility for referral, and, more generally, those whose care was initiated in an OIR with no PBT facility. This was observed for all cancer types, but the largest disparities were observed for ependymoma, medulloblastoma and craniopharyngioma, for which the associations were strongest (Supp. Tables 2 & 3). Nonetheless, when stratifying by OIR status (with / without PBT), the associations with clinical factors remained similar to those reported in Table 3 (Suppl. Table 4). While the effect of the OIR or centre type at care initiation remained constant over time, the likelihood of receiving PBT increased over time in a larger extent for for patients residing close to a PBT centre than for patients living further (p-value for interaction with time < 0.01, Table 4; Suppl. Figure 2).

Patients living in the most deprived areas had a lower adjusted likelihood of receiving PBT [OR_a_ for the most deprived tertile (3^rd^ tertile, T3) versus the least deprived one (1^st^ tertile, T1) = 0.69 (95%CI: 0.55-0.87), Table 3], especially those diagnosed with ependymoma [OR_a_ for T3 versus T1 = 0.31 (95%CI: 0.17-0.57)] or medulloblastoma [OR_a_ for T3 versus T1 = 0.43 (95%CI: 0.24-0.77), Suppl. Tables 2 & 3].

This trend did not significantly change over time (p-value for interaction with time = 0.88, Table 4). We did not observe any significant interaction between residential deprivation and patient’s home distance to the closest PBT facility (p-value for interaction = 0.17, Suppl. Table 5), nor with whether care was initiated in an OIR with a PBT facility (p-value for interaction = 0.51, Suppl. Table 6). However, there was a borderline significant trend for a modification of the residential deprivation effect according to whether care was initiated in a PBT facility or not, especially for CNS tumour cases (p-value for interaction = 0.06, Suppl. Table 7). When care was initiated in a centre with no PBT on-site and no agreement with a PBT centre, the likelihood of receiving PBT was lower for patients living in the most deprived areas [OR_a_ for one-decile residential deprivation increment = 0.92 (95%CI: 0.86-0.98)]. There was a similar association for centres with a bilateral agreement with a PBT facility. However, the association was no longer significant when care was initiated in a PBT facility [OR_a_ for one-decile residential deprivation increment = 1.02 (95%CI: 0.94-1.12)].

### Variability across initial care centres

The proportion of patients treated with PBT varied across the 35 initial care centres from 0% to 49% (interquartile range: 6%-12%). The ten centres with highest likelihood of PBT use included the three PBT facilities, one with a bilateral agreement for direct access to PBT and six others with no PBT on site and no formal agreement with PBT facility (Suppl. Figure 3). Before and after adjustment for individual-level variables (to account for potential differences in the distribution of individual factors among centres), the estimated ICCs were 15.7% (95%CI: 8.7-23.8%) and 21.0% (95%CI: 13.2-28.6%), respectively, indicating that one-fifth of the total variability in PBT use was attributable to differences between initial care centres. When adding centre-level variables, the estimated ICC was 17.3% (95%CI: 12.1-25.2%). When further focusing on the six main PBT indications, it was 22.0% (95%CI: 10.1-36.4%).

## DISCUSSION

Nearly 30% of children and adolescents receiving external beam radiotherapy are now treated with protons in France. CNS tumours and rhabdomyosarcoma accounted for the vast majority of treated diseases. The use of PBT was associated with clinical, patient-level factors (i.e., age, tumour type, presence of metastases, and treatment line). However, there were geographical disparities, with a lower likelihood of PBT use for patients living in the most deprived and/or most distant areas (except overseas departments). In addition to clinical and geographical factors, PBT use also varied across the care initiation centres.

In the study period, the most frequently treated diseases were craniopharyngioma, medulloblastoma, ependymoma, low-grade glioma, and rhabdomyosarcoma. These five diseases represented 65% of the paediatric patients treated with PBT. This pattern of PBT use is broadly consistent with current evidence regarding the potential benefits of proton therapy in reducing treatment-related toxicities^6^.

The distribution of cancer types is also similar to that reported in North America^16,17^. Over time, while PBT availability increased in the country (from one centre in 2006 to three centres in 2018), and irradiation techniques evolved to allow more complex treatment plans including craniospinal irradiation, the frequency of PBT use increased. This was observed for all diseases, but in a larger extent for medulloblastoma, which requires pencil beam scanning, than for other diseases. During the study period, the number of rare indications (e.g., lymphoma, renal tumours and extra-cranial bone tumours) and metastatic diseases treated with PBT also increased over time.

Across all clinical indications, the likelihood of receiving PBT rather than XRT was associated with patient’s place of residence at diagnosis. There were large discrepancies in the frequency of PBT use across the administrative departments (in 2018-2021, the frequency of patients treated with PBT exceeded 30% in 17 departments, while this frequency was less than 10% in 22 other departments – Figure 1), and the OIRs. However, while the overall frequency of PBT use differed across the geographical units, the referral criteria were mostly similar across the OIRs, regardless of whether they included a PBT facility or not (Suppl. Table 4).

Part of the geographical disparities was related to the distance between patients’ homes and PBT centres. Except for patients residing in overseas departments, those living furthest from a PBT facility had the lowest likelihood of receiving PBT, and this disparity increased in the most recent years. Indeed, travelling far from home to get radiotherapy, which is usually a 1- to 3-month-long treatment, is likely to be an economic burden for families. In addition to the possibility of having patient transportation-related costs covered by healthcare insurance, institutions and charity organizations offer a valuable support to cover additional transportation expenses and provide accommodation. However, as reported in a large qualitative study conducted in the United Kingdom (having a universal healthcare insurance scheme as France) among secondary and tertiary care providers, information about existing support services, and their accessibility to all patients who need them, may be limited^18^. In addition, support may be provided through retrospective reimbursement and may not cover expenses for patients’ relatives, especially transportation costs. Care pathways also involve indirect and concomitant costs, such as time off work for carers, which can be particularly burdensome for the most deprived families.

As previously reported in the U.S.^19–22^, deprivation status was associated with the probability of receiving PBT. In France, patients living in the most deprived areas had a 20% lower likelihood of receiving PBT than those living in the least deprived areas, and this estimate remained constant over time even as new PBT centres opened. Importantly, this ecological measure is not a direct measure of the socioeconomic status of individual families, even though they obviously correlate (Suppl. Figure 3); the residential deprivation index also reflects factors related to accessibility and affordability of healthcare services and transports. However, our results are consistent with those reported in a 2018/2019-nationwide study among adult cancer patients^23^.

This study reported that, in France, although the population benefits from a universal healthcare coverage, individual socio-environmental characteristics (i.e., inaccessibility to public transport, familial hardship, social isolation, insecurity, economic deprivation) were negatively associated with cancer care (including radiotherapy) expertise indexes of the centre where patients received oncological care. More generally, access to advanced, precision cancer treatments (e.g., immunotherapy and targeted therapy) can be reduced among patients with lower socio-economic status, even though this pattern was not observed in all settings (countries, cancer types, etc.)^24^.

Although we found no overall interaction between residential deprivation and distance from the patient’s home to the closest PBT facility, no socioeconomic disparities were observed in the particular subgroup of patients whose care was initiated in a PBT facility (Suppl. Table 7). Most of those patients indeed lived very close to the PBT facility in urban areas, and therefore, travel and accommodation-related constraints may have been less important, even for the most deprived families, than for those whose care was initiated in a non-PBT centre. It is also possible that those families benefited from a greater access to charity-funded support or a better information about available support services. Qualitative research in the specific context of paediatric oncology would help to better understand the social factors and processes in play in PBT access, which may also include language, health literacy, and cultural factors^18^.

Beyond clinical, geographical, socioeconomic and organisational factors, the likelihood of PBT use varied across care initiation centres. The inter-centre variability was little explained by the measured patient- and centre-level factors, including the distance to PBT centre, residential deprivation, or whether PBT was available at the initial care centre or at another centre with a formal agreement for direct access or facilitated referral. Possible reasons might be related to medical doctors’ preference, in a context where there is still no high-level evidence about the superiority of PBT over XRT in most situations^6^. Organizational factors might also affect PBT use, particularly limited possibilities for general anaesthesia and longer delays to treatment in overloaded centres. The lack of financial incentives for PBT referral, or management of complex treatment plans, is also a possible contributor. The French Society of Radiation Oncology 2026 report underlined that the current financing system is not adapted to contemporary radiotherapy. Indeed, with an increasing technical complexity, PBT requires additional resources for treatment planning, quality assurance, maintenance of the equipment^25^.

The study benefited from high-quality data collected at a nationwide level, and we were able to investigate a wide range of individual, geographical and centre-level information. The main limitations were the lack of individual socioeconomic data. Although we measured residential deprivation at a small geographical level - with a substantial correlation between individual and residential deprivation, some individual variability remains within IRIS.

Our results warrant for using complementary qualitative approaches for better understanding the barriers and levers among the caregivers and the families for PBT use. Finally, a lower use of PBT should not be interpreted as inappropriate care: in the absence of high-level evidence of superiority for most indications, a lower referral rate may reflect legitimate clinical judgement as much as unequal access. Our results suggest, however, that the determinants of that judgement include factors that are unrelated to tumour characteristics.

These findings highlight the need for refined recommendations on referral criteria for PBT, based on increased evidence on the long-term benefits of PBT. For these purposes, our results underline the importance of taking into account geographical and socioeconomic factors when comparing patients treated with PBT and XRT in observational studies (even in countries with national healthcare insurance), when the outcomes under study may themselves be influenced by such factors. Reducing the disparities described here would also require systematically documenting PBT eligibility in multidisciplinary tumour boards, harmonising referral pathways through the OIR network, and ensuring adequate travel and accommodation support.

In conclusion, access to PBT for paediatric patients increased substantially in France between 2006 and 2021, with a broadening of the clinical situations in which PBT was used. However, PBT use remained associated with geographical, socioeconomic and organizational factors, beyond tumour characteristics, and a wide practice heterogeneity across centres. To ensure an equitable access to this resource-intensive treatment, barriers to referral and access should be understood, and evidence-based criteria for PBT referral clarified.

## Data Availability

De-identified individual participant data supporting the results reported in this article, along with a data dictionary defining each field in the set, can be made available to others upon reasonable request. The study protocol is also available upon reasonable request to the authors. Access can be granted to researchers who submit a proposal to the CCOP website (https://francecohortes.org/cohortes/annuaire-des-cohortes/HOPE-EPI-CCOP), and sign a data access agreement, subject to approval by the CCOP scientific committee.

## CONTRIBUTORS

All authors meet all four criteria for authorship in the ICMJE Recommendations:

1) Substantial contribution to the conception or design of the work; or the acquisition, analysis, or interpretation of data for the work
2) Drafting the work or reviewing it critically for important intellectual content
3) Final approval of the version to be published
4) Agreement to be accountable for all aspects of the work in ensuring that questions related to the accuracy or integrity of any part of the work are appropriately investigated and resolved

The authors’ specific contributions are described below.

### Conception and Design

Neige JOURNY

### Data curation

Boris SCHWARTZ, Nicolas SIMON, Lucie VIGNON

### Formal analysis

Boris SCHWARTZ

### Investigation

Boris SCHWARTZ, Claire POULALHON, Emmanuel DESANDES, Claire ALAPETITE, Jordan BOUTER, Christelle DUFOUR, Brice FRESNEAU, William GEHIN, Sylvie HELFRE, Emmanuel JOUGLAR, Valentine MARTIN, Gwen MENVIELLE, Véronique MINARD-COLIN, Fernand MISSOHOU, Jeanne RIVERAIN, Noura SELLAMI, Nicolas SIMON, Lucie VIGNON, Juliette THARIAT, Diana MITREA, Neige JOURNY

### Methodology

Boris SCHWARTZ, Neige JOURNY, Claire POULALHON, Emmanuel DESANDES

### Project administration

Claire POULALHON

### Software

Nicolas SIMON

### Writing – original draft

Boris SCHWARTZ, Neige JOURNY

### Writing – review, editing and approval

Claire POULALHON, Emmanuel DESANDES, Claire ALAPETITE, Jordan BOUTER, Christelle DUFOUR, Brice FRESNEAU, William GEHIN, Sylvie HELFRE, Emmanuel JOUGLAR, Valentine MARTIN, Gwen MENVIELLE, Véronique MINARD-COLIN, Fernand MISSOHOU, Jeanne RIVERAIN, Noura SELLAMI, Nicolas SIMON, Lucie VIGNON, Juliette THARIAT, Diana MITREA

## DECLARATION OF INTERESTS

The authors declare no conflicts of interest.

## DATA SHARING

De-identified individual participant data supporting the results reported in this article, along with a data dictionary defining each field in the set, can be made available to others upon reasonable request. The study protocol is also available. Access can be granted to researchers who submit a proposal to the CCOP website (https://francecohortes.org/cohortes/annuaire-des-cohortes/HOPE-EPI-CCOP), and sign a data access agreement, subject to approval by the CCOP scientific committee.

## ACKNOWLEDGMENTS

The study used data from the Childhood Cancer Observation Platform (HOPE-EPI/CCOP project), a paediatric oncology research infrastructure based on the National Childhood Cancer Registry (RNCE), funded by the National Cancer Institute (INCa) and the National Research Agency (ANR) — governmental ‘investment for the future’ program, ANR 10-COHO-0009 grant. Data analysis was partly funded by grant agreement No. 847707 of the European Union’s EURATOM Research and Training Programme as part of the HARMONIC (“Health effects of cArdiac fluoRoscopy and MOderN radIotherapy in paediatriCs”) project.

## ETHICS STATEMENT

Ethical approval was granted *by the national data protection agency [CNIL] under number 900183*.

### Disclosure of results before publication

Preliminary results were presented at two conferences:

- Particle Therapy Co-Operative Group (PTCOG) conference 2026: Geographical disparities in the rising use of proton therapy for pediatric patients in France. Int J Particle Ther 2026;21:101383. DOI:10.1016/j.ijpt.2026.101383
- European Society for Radiotherapy and Oncology (ESTRO) conference 2026: “Geographical and socio-economic disparities in the rising use of proton beam therapy for paediatric patients in France”.

#### Use of Artificial Intelligence (AI)

AI was not used for this work.

#### Registration number

This study was not designed as a clinical trial and therefore does not have a clinical trial registration number.

## Notes

### Competing Interest Statement

The authors have declared no competing interest.

### Author Declarations

Ethical approval was granted by the French national data protection agency [CNIL] under number 900183. The datasets used for the study were de identified.

## REFERENCES

1. Jairam V, Roberts KB, Yu JB. Historical trends in the use of radiation therapy for pediatric cancers: 1973-2008. Int J Radiat Oncol Biol Phys 2013; 85(3): e151–5.

2. Botta L, Gatta G, Capocaccia R, et al. Long-term survival and cure fraction estimates for childhood cancer in Europe (EUROCARE-6): results from a population-based study. Lancet Oncol 2022; 23(12): 1525–36.

3. Armstrong GT, Kawashima T, Leisenring W, et al. Aging and risk of severe, disabling, life-threatening, and fatal events in the childhood cancer survivor study. J Clin Oncol 2014; 32(12): 1218–27.

4. Yan S, Ngoma TA, Ngwa W, Bortfeld TR. Global democratisation of proton radiotherapy. The Lancet Oncology 2023; 24(6): e245–e54.

5. Journy N, Indelicato DJ, Withrow DR, et al. Patterns of proton therapy use in pediatric cancer management in 2016: An international survey. Radiother Oncol 2019; 132: 155–61.

6. Esiashvili N, Indelicato DJ, Mahajan A, et al. Selection of the Most Appropriate Radiation Treatment Modality for Children’s Cancers: A Paediatric Radiation Oncology Society (PROS) Position Paper on the Ethical Utilization of Proton Therapy. Pediatr Blood Cancer 2026; 73(2): e32155.

7. Baliga S, Gallotto S, Bajaj B, et al. Decade-long disease, secondary malignancy, and brainstem injury outcomes in pediatric and young adult medulloblastoma patients treated with proton radiotherapy. Neuro-oncology 2022; 24(6): 1010–9.

8. Indelicato DJ, Rotondo RL, Uezono H, et al. Outcomes Following Proton Therapy for Pediatric Low-Grade Glioma. Int J Radiat Oncol Biol Phys 2019; 104(1): 149–56.

9. Greenberger BA, Pulsifer MB, Ebb DH, et al. Clinical outcomes and late endocrine, neurocognitive, and visual profiles of proton radiation for pediatric low-grade gliomas. Int J Radiat Oncol Biol Phys 2014; 89(5): 1060–8.

10. Jimenez RB, Ahmed S, Johnson A, et al. Proton Radiation Therapy for Pediatric Craniopharyngioma. Int J Radiat Oncol Biol Phys 2021; 110(5): 1480–7.

11. Yock TI, Yeap BY, Ebb DH, et al. Long-term toxic effects of proton radiotherapy for paediatric medulloblastoma: a phase 2 single-arm study. Lancet Oncol 2016; 17(3): 287–98.

12. Merchant TE, Hoehn ME, Khan RB, et al. Proton therapy and limited surgery for paediatric and adolescent patients with craniopharyngioma (RT2CR): a single-arm, phase 2 study. The Lancet Oncology 2023; 24(5): 523–34.

13. Claude L, Bouter J, Goudjil F, et al. Guide for paediatric radiotherapy procedures: 2025 update. Cancer radiotherapie : journal de la Societe francaise de radiotherapie oncologique 2025; 29(7-8): 104756.

14. La protonthérapie, indications et capacité de traitement, juin 2016, appui à la décision , INCa, septembre 2016.

15. Rey G, Jougla E, Fouillet A, Hemon D. Ecological association between a deprivation index and mortality in France over the period 1997 - 2001: variations with spatial scale, degree of urbanicity, age, gender and cause of death. BMC Public Health 2009; 9: 33.

16. Lawell MP, Indelicato DJ, Paulino AC, et al. An open invitation to join the Pediatric Proton/Photon Consortium Registry to standardize data collection in pediatric radiation oncology. Br J Radiol 2020; 93(1107): 20190673.

17. Tseng YD, Hartsell W, Tsai H, et al. Proton therapy patterns of care among pediatric and adult patients with CNS tumors. Neuro-oncology 2018; 20(11): 1556–7.

18. Brennan L, Brewster L, Lunn J, Isba R. Barriers to Accessing Pediatric Health Care: A Focus on Health Equity in the UK. Pediatrics 2025; 156(Suppl 1).

19. Shen CJ, Hu C, Ladra MM, Narang AK, Pollack CE, Terezakis SA. Socioeconomic factors affect the selection of proton radiation therapy for children. Cancer 2017; 123(20): 4048–56.

20. Kopecky AS, Khan AJ, Pan W, Drachtman R, Parikh RR. Outcomes and patterns of care in a nationwide cohort of pediatric medulloblastoma: Factors affecting proton therapy utilization. Advances in radiation oncology 2017; 2(4): 588–96.

21. Odei B, Frandsen JE, Boothe D, Ermoian RP, Poppe MM. Patterns of Care in Proton Radiation Therapy for Pediatric Central Nervous System Malignancies. Int J Radiat Oncol Biol Phys 2017; 97(1): 60–3.

22. Weil CR, Lew FH, Williams VM, Burt LM, Ermoian RP, Poppe MM. Patterns of Care and Utilization Disparities in Proton Radiation Therapy for Pediatric Central Nervous System Malignancies. Advances in radiation oncology 2022; 7(6): 100868.

23. Jochum F, Hamy AS, Gougis P, et al. Effects of gender and socio-environmental factors on health-care access in oncology: a comprehensive, nationwide study in France. EClinicalMedicine 2023; 65: 102298.

24. Norris RP, Dew R, Sharp L, et al. Are there socio-economic inequalities in utilization of predictive biomarker tests and biological and precision therapies for cancer? A systematic review and meta-analysis. BMC Med 2020; 18(1): 282.

25. Livre Blanc, La radiothérapie oncologique en France 2026. SFRO, PARIS 2026. 2026.

