## Supplementary Material for "Practice heterogeneity accompanying the rising use of proton therapy for paediatric patients: a nationwide study in France, 2006-2021"

### SUPPLEMENTAL MATERIAL

Suppl. Table 1. Characteristics of paediatric neoplasms diagnosed who were treated or not with proton beam therapy (PBT) as part of their initial or subsequent treatment, according to the time period of diagnosis

Suppl. Table 2: Adjusted odds-ratios and 95% confidence intervals reflecting associations between year of diagnosis, socioeconomic and geographical factors with the probability of receiving proton beam therapy (PBT, alone or in addition to photons or electrons) versus no PBT, for different CNS tumour types

Suppl. Table 3: Adjusted odds-ratios and 95% confidence intervals reflecting associations between year of diagnosis, socioeconomic and geographical factors with the probability of receiving proton beam therapy (PBT, alone or in addition to photons or electrons) versus no PBT, for any cancer type and different non-CNS tumour types

Suppl. Table 4. Adjusted odds-ratios (ORs) and 95% confidence intervals (95%CI) for the associations between clinical, geographical and socioeconomic factors with the probability of receiving proton beam therapy (PBT, alone or in addition to photons or electrons) versus no PBT, stratified according to whether care was initiated in an Interregional Referral Hospital Network for Pediatric Oncology (OIR) with a PBT centre or not.

Suppl. table 5: Adjusted odds-ratios (ORs) and 95% confidence intervals (95%CI) reflecting associations between the deprivation index of the patient’s place of residence at the time of diagnosis and the probability of receiving proton beam therapy (PBT, alone or in addition to photons or electrons) versus no PBT, according to the distance between home and the nearest PBT centre

Suppl. Table 6. Adjusted odds-ratios (ORs) and 95% confidence intervals (95%CI) reflecting associations between the deprivation index of the patient’s place of residence at the time of diagnosis and the probability of receiving proton beam therapy (PBT, alone or in addition to photons or electrons) versus no PBT, according to the cancer type and whether care was initiated in a Interregional Referral Hospital Network for Pediatric Oncology (OIR) where a PBT facility is located or not

Suppl. Table 7: Adjusted odds-ratios (ORs) and 95% confidence intervals (95%CI) reflecting associations between the deprivation index of the patient’s place of residence at the time of diagnosis and the probability of receiving proton beam therapy (PBT, alone or in addition to photons or electrons) versus no PBT, according to the cancer type and whether Initial Care Centre has a PBT facility on-site or an agreement for direct access of, or patient transfer to an external PBT facility

Suppl. Figure 1. Proportion of paediatric neoplasms treated with proton beam therapy (PBT) among cases receiving external beam radiotherapy (excluding total body irradiation) in France in the period 2006-2021, according to the cancer type

Suppl. Figure 2. Adjusted odds-ratios and 95% confidence intervals reflecting associations between initial care centres and the probability of receiving proton beam therapy (PBT, alone or in addition to photons or electrons) versus no PBT, with adjustment for individual- and centre-level covariates

Suppl. Figure 3. Distribution of the Deprivation Index (Fdep), in deciles, according to socioeconomic status of individual families

**Suppl. Table 1. Characteristics of paediatric neoplasms diagnosed who were treated or not with proton beam therapy (PBT) as part of their initial or subsequent treatment, according to the time period of diagnosis**

| | | **2006-2014** | | | | **2015-2017** | | | | **2018-2021** | | | |
|---|---|---|---|---|---|---|---|---|---|---|---|---|---|
| | | PBT | | No PBT | | PBT | | No PBT | | PBT | | No PBT | |
| | | N | *(%)* | N | *(%)* | N | *(%)* | N | *(%)* | N | *(%)* | N | *(%)* |
| Total | | 246 | *(100)* | 3675 | *(100)* | 232 | *(100)* | 1336 | *(100)* | 400 | *(100)* | 1524 | *(100)* |
| Sex | Male | 131 | *(53)* | 2078 | *(57)* | 130 | *(56)* | 762 | *(57)* | 229 | *(57)* | 857 | *(56)* |
| | Female | 115 | *(47)* | 1597 | *(43)* | 102 | *(44)* | 574 | *(43)* | 171 | *(43)* | 667 | *(44)* |
| Age at diagnosis, in years* | 0-4 | 63 | *(26)* | 873 | *(24)* | 57 | *(25)* | 256 | *(19)* | 92 | *(23)* | 324 | *(21)* |
| | 4-8 | 67 | *(27)* | 941 | *(26)* | 59 | *(25)* | 293 | *(22)* | 108 | *(27)* | 326 | *(21)* |
| | 8-13 | 74 | *(30)* | 985 | *(27)* | 71 | *(31)* | 346 | *(26)* | 104 | *(26)* | 359 | *(24)* |
| | 13 and more | 42 | *(17)* | 876 | *(24)* | 45 | *(19)* | 441 | *(33)* | 96 | *(24)* | 515 | *(34)* |
| Cancer type | CNS tumours: Ependymomas | 29 | *(12)* | 181 | *(5)* | 32 | *(14)* | 57 | *(4)* | 47 | *(12)* | 59 | *(4)* |
| | CNS tumours: Medulloblastomas | 13 | *(5)* | 379 | *(10)* | 31 | *(13)* | 161 | *(12)* | 82 | *(20)* | 136 | *(9)* |
| | CNS tumours: Craniopharyngiomas | 76 | *(31)* | 20 | *(1)* | 45 | *(19)* | 4 | *(0)* | 52 | *(13)* | 16 | *(1)* |
| | CNS tumours: Others | 39 | *(16)* | 252 | *(7)* | 40 | *(17)* | 81 | *(6)* | 67 | *(17)* | 115 | *(8)* |
| | CNS tumours: Glioma | 33 | *(13)* | 526 | *(14)* | 18 | *(8)* | 225 | *(17)* | 27 | *(7)* | 269 | *(18)* |
| | High grade glioma | 1 | *(0)* | 269 | *(7)* | 0 | *(0)* | 157 | *(12)* | 11 | *(3)* | 223 | *(15)* |
| | Low grade glioma | 31 | *(13)* | 122 | *(3)* | 17 | *(7)* | 24 | *(2)* | 12 | *(3)* | 25 | *(2)* |
| | Unknown grade glioma | 1 | *(0)* | 135 | *(4)* | 1 | *(0)* | 44 | *(3)* | 4 | *(1)* | 21 | *(1)* |
| | Ewing sarcoma (except limbs) | 6 | *(2)* | 159 | *(4)* | 14 | *(6)* | 76 | *(6)* | 13 | *(3)* | 80 | *(5)* |
| | Other malignant bone tumours | 8 | *(3)* | 129 | *(4)* | 8 | *(3)* | 73 | *(5)* | 15 | *(4)* | 64 | *(4)* |
| | Rhabdomyosarcomas (except limbs) | 28 | *(11)* | 253 | *(7)* | 33 | *(14)* | 81 | *(6)* | 44 | *(11)* | 99 | *(6)* |
| | Other malignant soft-tissue tumours and extraosseous sarcomas | 5 | *(2)* | 239 | *(7)* | 2 | *(1)* | 108 | *(8)* | 14 | *(4)* | 144 | *(9)* |
| | Lymphoma | 32 | *(13)* | 452 | *(12)* | 0 | *(0)* | 164 | *(12)* | 8 | *(2)* | 140 | *(9)* |
| | Other tumours | 9 | *(4)* | 1085 | *(30)* | 9 | *(4)* | 306 | *(23)* | 31 | *(8)* | 402 | *(26)* |
| Metastases at the time of diagnosis | No | 240 | *(98)* | 2827 | *(77)* | 213 | *(92)* | 977 | *(73)* | 340 | *(85)* | 1072 | *(70)* |
| | Yes | 6 | *(2)* | 848 | *(23)* | 19 | *(8)* | 359 | *(27)* | 60 | *(15)* | 452 | *(30)* |
| Surgery as part of initial or subsequent treatment | No | 47 | *(19)* | 1263 | *(34)* | 48 | *(21)* | 484 | *(36)* | 92 | *(23)* | 563 | *(37)* |
| | Yes | 199 | *(81)* | 2412 | *(66)* | 184 | *(79)* | 852 | *(64)* | 308 | *(77)* | 961 | *(63)* |
| Chemotherapy as part of initial or subsequent treatment | No | 122 | *(50)* | 437 | *(12)* | 91 | *(39)* | 168 | *(13)* | 134 | *(34)* | 192 | *(13)* |
| | Yes | 124 | *(50)* | 3238 | *(88)* | 141 | *(61)* | 1168 | *(87)* | 266 | *(66)* | 1332 | *(87)* |
| Treatment line for EBRT | Initial | 168 | *(68)* | 2850 | *(78)* | 159 | *(69)* | 896 | *(67)* | 293 | *(73)* | 1059 | *(69)* |
| | Relapse | 45 | *(18)* | 502 | *(14)* | 13 | *(6)* | 130 | *(10)* | 14 | *(4)* | 79 | *(5)* |

| | | 2006-2014 | | | | 2015-2017 | | | | 2018-2021 | | | |
|---|---|---|---|---|---|---|---|---|---|---|---|---|---|
| | | PBT | | No PBT | | PBT | | No PBT | | PBT | | No PBT | |
| | | N | *(%)* | N | *(%)* | N | *(%)* | N | *(%)* | N | *(%)* | N | *(%)* |
| | Refractory | 16 | *(7)* | 61 | *(2)* | 21 | *(9)* | 83 | *(6)* | 27 | *(7)* | 99 | *(6)* |
| | Unknown | 17 | *(7)* | 262 | *(7)* | 39 | *(17)* | 227 | *(17)* | 66 | *(16)* | 287 | *(19)* |
| Care initiation in an Interregional Referral Hospital Network for Pediatric Oncology where a PBT centre is located | No | 114 | *(46)* | 2706 | *(74)* | 95 | *(41)* | 932 | *(70)* | 142 | *(36)* | 851 | *(56)* |
| | Yes | 132 | *(54)* | 969 | *(26)* | 137 | *(59)* | 404 | *(30)* | 258 | *(64)* | 673 | *(44)* |
| Initial Care Centre | Having a PBT facility on-site | 58 | *(24)* | 289 | *(8)* | 58 | *(25)* | 99 | *(7)* | 103 | *(26)* | 110 | *(7)* |
| | Having an agreement for direct access of, or patient transfer to an external PBT facility | 42 | *(17)* | 400 | *(11)* | 44 | *(19)* | 216 | *(16)* | 81 | *(20)* | 331 | *(22)* |
| | No PBT facility on-site, or agreement for direct access or patient transfer | 146 | *(59)* | 2986 | *(81)* | 130 | *(56)* | 1021 | *(76)* | 216 | *(54)* | 1083 | *(71)* |
| Deprivation index of the patient’s place of residence at the time of diagnosis | Tertile 1 (less deprived) | 83 | *(34)* | 1076 | *(29)* | 90 | *(39)* | 347 | *(26)* | 131 | *(33)* | 411 | *(27)* |
| | Tertile 2 | 101 | *(41)* | 1431 | *(39)* | 74 | *(32)* | 546 | *(41)* | 139 | *(35)* | 574 | *(38)* |
| | Tertile 3 (most deprived) | 55 | *(22)* | 1105 | *(30)* | 47 | *(20)* | 379 | *(28)* | 99 | *(25)* | 441 | *(29)* |
| | Unknown | 7 | *(3)* | 63 | *(2)* | 21 | *(9)* | 64 | *(5)* | 31 | *(8)* | 98 | *(6)* |
| Distance from home to the PBT centre, in km | Less than 20 | 19 | *(8)* | 220 | *(6)* | 30 | *(13)* | 78 | *(6)* | 44 | *(11)* | 71 | *(5)* |
| | 20-200 | 113 | *(46)* | 1413 | *(38)* | 102 | *(44)* | 509 | *(38)* | 185 | *(46)* | 557 | *(37)* |
| | More than 200 | 107 | *(43)* | 1982 | *(54)* | 79 | *(34)* | 685 | *(51)* | 140 | *(35)* | 798 | *(52)* |
| | Overseas | 4 | *(2)* | 47 | *(1)* | 14 | *(6)* | 37 | *(3)* | 21 | *(5)* | 34 | *(2)* |
| | Unknown | 3 | *(1)* | 13 | *(0)* | 7 | *(3)* | 27 | *(2)* | 10 | *(2)* | 64 | *(4)* |

*all cases diagnosed before the age of 15 years were registered in the overall study period (2006-2021), while cases diagnosed at the age of 15 to <18 years were registered only since 2011. CNS: Central Nervous System

**Suppl. Table 2: Adjusted odds-ratios and 95% confidence intervals reflecting associations between year of diagnosis, socioeconomic and geographical factors with the probability of receiving proton beam therapy (PBT, alone or in addition to photons or electrons) versus no PBT, <u>for different CNS tumour types</u>**

| | | **Ependymoma (n=405)** | | **Cranio-pharyngioma (n=213)** | | **High-Grade Glioma (n=661)** | | **Low-Grade Glioma (n=230)** | | **Medulloblastoma (n=802)** | |
| --- | --- | --- | --- | --- | --- | --- | --- | --- | --- | --- | --- |
| Deprivation index of the patient’s place of residence at the time of diagnosis (ref: Tertile 1, less deprived)[2] | Tertile 2 | **0·36** | **(0·20-0·66)** | 0·98 | (0·37-2·59) | 1·51 | (0·33-7·03) | 1·74 | (0·82-3·71) | **0·54** | **(0·31-0·92)** |
| | Tertile 3 (most deprived) | **0·31** | **(0·17-0·58)** | 0·41 | (0·15-1·16) | 3·23 | (0·81-12·81) | 0·67 | (0·28-1·63) | **0·54** | **(0·30-0·98)** |
| | Unknown | 1·83 | (0·53-6·23) | 1·19 | (0·18-7·77) | NE | NE | 0·81 | (0·09-7·32) | 1·31 | (0·35-4·85) |
| Care initiation in an Interregional Referral Hospital Network for Pediatric Oncology where a PBT centre is located (ref: No)[1] | | **6.65** | **(3·78-11·70)** | **6·19** | **(2·48-15·33)** | 1·55 | (0·54-4·39) | **2·37** | **(1·15-4·90)** | **3·78** | **(2·29-6·23)** |
| Initial Care Centre (ref: no PBT facility on-site or agreement)[1] | PBT facility on-site | **8·91** | **(3·22-24·78)** | **10·12** | **(2·20-46·53)** | **5·23** | **(1·73-15·80)** | 1·66 | (0·53-5·16) | **9·90** | **(4·95-19·69)** |
| | Agreement for direct access of, or patient transfer to an external PBT facility | **2·31** | **(1·28-4·18)** | 1·25 | (0·38-4·14) | 0·47 | (0·10-2·34) | 0·93 | (0·37-2·29) | **1·73** | **(1·04-2·89)** |
| Distance from home to the closest PBT facility (ref: >200), in km[1,3] | Less than 20 | **5·74** | **(2·18-15·18)** | **32·77** | **(4·01-267·74)** | 2·19 | (0·22-22·20) | 2·13 | (0·79-5·70) | **4·31** | **(1·97-9·49)** |
| | 20 to less than 200 | **3·04** | **(1·79-5·16)** | 1·31 | (0·61-2·80) | 2·72 | (0·94-7·85) | 1·42 | (0·68-2·97) | **3·80** | **(2·27-6·36)** |
| | Overseas | **9·74** | **(3·71-25·53)** | 3·83 | (0·43-34·12) | NE | NE | NE | NE | 5·62 | (0·91-34·47) |
| | Unknown | 2·29 | (0·14-38·47) | 0·40 | (0·02-9·58) | NE | NE | NE | NE | 2·42 | (0·41-14·30) |

All models are adjusted for clinical factors, i.e., age at diagnosis, year of diagnosis, cancer type (except for analyses by cancer type subgroups), and metastases at the time of diagnosis (for medulloblastoma), and treatment line for EBRT. 1: Additional adjustment for the deprivation index of the patient’s place of residence at the time of diagnosis; 2: Additional adjustment for Initial Care Centre; 3: the ORs were not estimable for the categories “overseas” and “unknown”. CNS: Central Nervous System, NE: Not Estimable.

**Suppl. Table 3: Adjusted odds-ratios and 95% confidence intervals reflecting associations between year of diagnosis, socioeconomic and geographical factors with the probability of receiving proton beam therapy (PBT, alone or in addition to photons or electrons) versus no PBT, <u>for any cancer type and different non-CNS tumour types</u>**

| | | **Any cancer type (n=7413)** | | **Rhabdo-myosarcoma (except limbs) (n=547)** | | **Other malignant soft-tissue tumours and extraosseous sarcomas (n=539)** | | **Ewing sarcoma (except limbs) (n=348)** | | **Other malignant bone tumours (n=298)** | |
|---|---|---|---|---|---|---|---|---|---|---|---|
| Deprivation index of the patient’s place of residence at the time of diagnosis (ref: Tertile 1, less deprived)[2] | Tertile 2 | 0·85 | (0·70-1·01) | 1·13 | (0·61-2·10) | 1·11 | (0·38-3·25) | 0·52 | (0·20-1·32) | 1·27 | (0·46-3·49) |
| | Tertile 3 (most deprived) | **0·71** | **(0·58-0·87)** | 0·91 | (0·48-1·73) | 1·04 | (0·32-3·39) | 0·45 | (0·16-1·27) | 1·24 | (0·43-3·56) |
| | Unknown | 1·35 | (0·97-1·88) | 0·87 | (0·26-2·97) | NE | NE | 0·79 | (0·11-5·93) | 1·05 | (0·17-6·69) |
| Care initiation in an Interregional Referral Hospital Network for Pediatric Oncology where a PBT centre is located (ref: No)[1] | | **2.54** | **(2·18-2·94)** | **2·16** | **(1·31-3·56)** | 2·23 | (0·86-5·81) | **2·66** | **(1·20-5·93)** | 1·53 | (0·76-3·13) |
| Initial Care Centre (ref: no PBT facility on-site or agreement)[1] | PBT facility on-site | **4·48** | **(3·71-5·42)** | **3·37** | **(1·79-6·36)** | 2·62 | (0·93-7·32) | **4·62** | **(1·79-12·06)** | 1·77 | (0·64-4·85) |
| | Agreement for direct access of, or patient transfer to an external PBT facility | **1·29** | **(1·06-1·57)** | 1·28 | (0·66-2·48) | 0·48 | (0·12-1·97) | 1·15 | (0·34-3·94) | 0·89 | (0·32-2·48) |
| Distance from home to the closest PBT facility (ref: >200), in km[1,3] | Less than 20 | **2·96** | **(2·27-3·90)** | 0·90 | (0·25-3·25) | 1·28 | (0·14-11·94) | **7·45** | **(2·36-23·34)** | 1·55 | (0·35-6·82) |
| | 20 to less than 200 | **1·75** | **(1·49-2·05)** | **1·82** | **(1·12-2·97)** | 2·00 | (0·79-5·05) | 2·11 | (0·88-5·05) | 1·09 | (0·45-2·66) |
| | Overseas | **2·90** | **(1·99-4·22)** | 1·45 | (0·41-5·21) | NE | NE | NE | NE | NE | NE |
| | Unknown | **1·82** | **(1·06-3·10)** | 0·89 | (0·12-6·75) | NE | NE | 4·49 | (0·74-27·11) | 0·91 | (0·13-6·36) |

All models are adjusted for clinical factors, i.e., age at diagnosis, year of diagnosis, cancer type (except for analyses by cancer type subgroups), and metastases at the time of diagnosis (for any cancer type, rhabdo-myosarcoma, Ewing sarcoma and other malignant bone tumors), and treatment line for EBRT. 1: Additional adjustment for the deprivation index of the patient’s place of residence at the time of diagnosis; 2: Additional adjustment for Initial Care Centre; 3: the ORs were not estimable for the categories “overseas” and “unknown”. CNS: Central Nervous System, NE: Not Estimable.

**Suppl. Table 4. Adjusted odds-ratios (ORs) and 95% confidence intervals (95%CI) for the associations between clinical, geographical and socioeconomic factors with the probability of receiving proton beam therapy (PBT, alone or in addition to photons or electrons) versus no PBT, stratified according to whether care was initiated in an Interregional Referral Hospital Network for Pediatric Oncology (OIR) with a PBT centre or not.**

| | | **OIR with PBT** | | | | **OIR without PBT** | | | |
|---|---|---|---|---|---|---|---|---|---|
| | | **N PBT** | **N No PBT** | **OR** | **95% CI** | **N PBT** | **N No PBT** | **OR** | **95% CI** |
| Age at diagnosis, in year | *Continuous variable (by 1-year increment)* | 527 | 2046 | 0·96 | (0·93-0·99) | 351 | 4489 | 0·92 | (0·90-0·95) |
| Year of diagnosis, in year | *Continuous variable (by 1-year increment)* | 527 | 2046 | 1·19 | (1·16-1·23) | 351 | 4489 | 1·24 | (1·20-1·28) |
| Cancer type (ref: mean effect) | *CNS tumours* | | | | | | | | |
| | Ependymomas | 72 | 60 | 4·05 | (2·81-5·85) | 36 | 237 | 1·40 | (0·97-2·02) |
| | Medulloblastomas | 82 | 168 | 1·87 | (1·39-2·51) | 44 | 508 | 1·34 | (0·95-1·90) |
| | Craniopharyngiomas | 100 | 9 | 52·19 | (26·47-102·92) | 73 | 31 | 48·42 | (27·48-85·30) |
| | Other CNS tumours | 89 | 112 | 3·26 | (2·41-4·42) | 57 | 336 | 2·25 | (1·59-3·18) |
| | High grade glioma | 8 | 260 | 0·09 | (0·05-0·17) | 4 | 389 | 0·18 | (0·09-0·35) |
| | Low grade glioma | 33 | 55 | 2·70 | (1·67-4·38) | 27 | 116 | 4·98 | (3·15-7·87) |
| | Unknown grade glioma | 5 | 64 | 0·21 | (0·09-0·49) | 1 | 136 | 0·20 | (0·06-0·74) |
| | *Non-CNS tumours* | | | | | | | | |
| | Ewing sarcoma (except limbs) | 19 | 85 | 0·93 | (0·56-1·56) | 14 | 230 | 1·13 | (0·66-1·94) |
| | Other malignant bone tumours | 16 | 90 | 0·87 | (0·50-1·51) | 15 | 176 | 1·52 | (0·90-2·57) |
| | Rhabdomyosarcomas (except limbs) | 57 | 140 | 1·71 | (1·20-2·43) | 48 | 293 | 2·66 | (1·87-3·78) |
| | Other malignant soft-tissue tumours and extraosseous sarcomas | 11 | 194 | 0·26 | (0·15-0·46) | 10 | 297 | 0·40 | (0·21-0·75) |
| | Lymphoma | 6 | 191 | 0·19 | (0·10-0·36) | 2 | 565 | 0·06 | (0·02-0·22) |
| | Other tumours | 29 | 618 | 0·21 | (0·14-0·32) | 20 | 1175 | 0·25 | (0·15-0·40) |
| Metastases (ref: No) | Yes | 50 | 556 | 0·34 | (0·24-0·48) | 35 | 1103 | 0·36 | (0·24-0·52) |
| Treatment line for EBRT (ref: Initial) | Relapse | 34 | 247 | 0·41 | (0·28-0·60) | 38 | 464 | 0·92 | (0·65-1·30) |
| | Refractory | 37 | 126 | 0·56 | (0·33-0·93) | 27 | 117 | 0·98 | (0·55-1·73) |
| | Unknown | 66 | 128 | 1·51 | (1·10-2·06) | 56 | 648 | 0·84 | (0·62-1·14) |
| Deprivation index of the patient’s place of residence at the time of diagnosis (ref: Tier 1, less deprived) | Tertile 2 | 166 | 613 | 1·06 | (0·78-1·43) | 148 | 1938 | 0·90 | (0·67-1·21) |
| | Tertile 3 (most deprived) | 100 | 481 | 0·84 | (0·60-1·17) | 101 | 1444 | 0·73 | (0·52-1·02) |
| | Unknown | 49 | 156 | - | - | 10 | 69 | - | - |
| | Having a PBT facility on-site | 219 | 498 | 2·68 | (1·86-3·87) | 0 | 0 | - | - |

| | | **OIR with PBT** | | | | **OIR without PBT** | | | |
|---|---|---|---|---|---|---|---|---|---|
| | | **N PBT** | **N No PBT** | **OR** | **95% CI** | **N PBT** | **N No PBT** | **OR** | **95% CI** |
| Initial Care Centre (ref: no PBT facility on-site or agreement)** | Having an agreement for direct access of, or patient transfer to an external PBT facility | 139 | 871 | 0·73 | (0·52-1·05) | 28 | 76 | 2·48 | (1·46-4·24) |
| Distance from home to the closest PBT facility (ref: >200), in km** | Less than 20 | 85 | 312 | 1·41 | (0·85-2·34) | 8 | 57 | 2·85 | (1·24-6·53) |
| | 20 to less than 200 | 318 | 1350 | 1·27 | (0·85-1·90) | 82 | 1129 | 1·10 | (0·82-1·50) |
| | Overseas | 39 | 112 | - | - | 0 | 6 | - | - |
| | Unknown | 10 | 42 | - | - | 10 | 62 | - | - |

The multivariate analysis includes factors which are statistically associated with PBT in univariate analyses, and not strongly correlated with the other ones. ** Covariates included separately in the multivariate analysis due to multicollinearity. CNS: Central Nervous System

**Suppl. table 5: Adjusted odds-ratios (ORs) and 95% confidence intervals (95%CI) reflecting associations between the deprivation index of the patient’s place of residence at the time of diagnosis and the probability of receiving proton beam therapy (PBT, alone or in addition to photons or electrons) versus no PBT, according to the distance between home and the nearest PBT centre**

| **Deprivation Index** | **Less than 20 km** | | **20 to less than 200 km** | | **More than 200 km** | | **p-value for interaction between distance & deprivation index** |
|---|---|---|---|---|---|---|---|
| | **OR** | **95%CI** | **OR** | **95%CI** | **OR** | **95%CI** | |
| **Any cancer type** | | | | | | | 0·17 |
| By one decile increment | 0·87 | (0·79-0·97) | 0·93 | (0·90-0·96) | 0·96 | (0·92-1·00) | |
| **CNS tumours** | | | | | | | 0·38 |
| By one decile increment | 0·82 | (0·71-0·94) | 0·92 | (0·88-0·96) | 0·94 | (0·89-0·99) | |
| **Non-CNS tumours** | | | | | | | 0·17 |
| By one decile increment | 0·97 | (0·84-1·14) | 0·92 | (0·86-0·98) | 1·02 | (0·95-1·11) | |

CNS: Central Nervous System

**Suppl. Table 6. Adjusted odds-ratios (ORs) and 95% confidence intervals (95%CI) reflecting associations between the deprivation index of the patient’s place of residence at the time of diagnosis and the probability of receiving proton beam therapy (PBT, alone or in addition to photons or electrons) versus no PBT, according to the cancer type and whether care was initiated in a Interregional Referral Hospital Network for Pediatric Oncology (OIR) where a PBT facility is located or not**

| Deprivation Index | Care initiation in an OIR where no PBT facility was located | | Care initiation in an OIR where a PBT facility was located | | p-value for interaction between Care initiation & deprivation index |
| --- | --- | --- | --- | --- | --- |
| | **OR** | **95%CI** | **OR** | **95%CI** | |
| **Any cancer type** | | | | | 0·51 |
| By one decile increment | 0·96 | (0·92-1·00) | 0·95 | (0·91-0·98) | |
| **CNS tumours** | | | | | 0·95 |
| By one decile increment | 0·93 | (0·89-0·98) | 0·94 | (0·90-0·98) | |
| **Non-CNS tumours** | | | | | 0·19 |
| By one decile increment | 1·01 | (0·94-1·08) | 0·96 | (0·90-1·02) | |

CNS: Central Nervous System

**Suppl. Table 7: Adjusted odds-ratios (ORs) and 95% confidence intervals (95%CI) reflecting associations between the deprivation index of the patient’s place of residence at the time of diagnosis and the probability of receiving proton beam therapy (PBT, alone or in addition to photons or electrons) versus no PBT, according to the cancer type and whether Initial Care Centre has a PBT facility on-site or an agreement for direct access of, or patient transfer to an external PBT facility**

| **Deprivation Index** | **No PBT facility on-site or agreement** | | **Agreement for direct access of, or patient transfer to an external PBT facility** | | **PBT facility on-site** | | **p-value for interaction between Initial Care Centre & deprivation index** |
|---|---|---|---|---|---|---|---|
| | **OR** | **95%CI** | **OR** | **95%CI** | **OR** | **95%CI** | |
| **Any cancer type** | | | | | | | 0·12 |
| By one decile increment | 0·94 | (0·90-0·97) | 0·92 | (0·87-0·98) | 0·99 | (0·93-1·05) | |
| **CNS tumours** | | | | | | | 0·06 |
| By one decile increment | 0·91 | (0·87-0·95) | 0·92 | (0·86-0·98) | 1·02 | (0·94-1·12) | |
| **Non-CNS tumours** | | | | | | | 0·72 |
| By one decile increment | 0·98 | (0·92-1·04) | 0·93 | (0·82-1·07) | 0·98 | (0·89-1·07) | |

CNS: Central Nervous System

**Ependymomas**

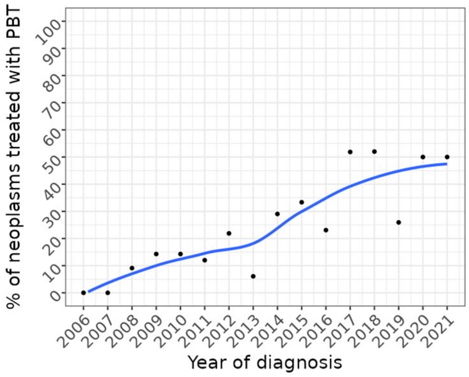


**Medulloblastomas**

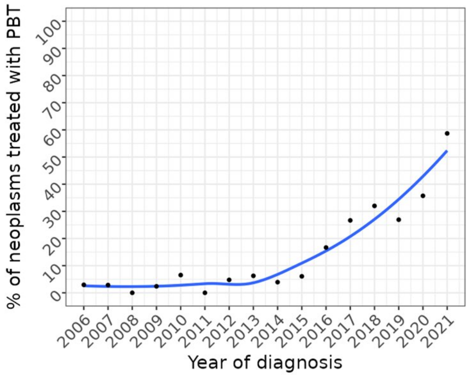


**Craniopharyngiomas**

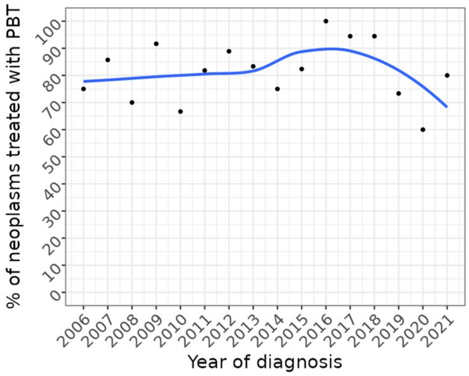


**Other CNS tumours**

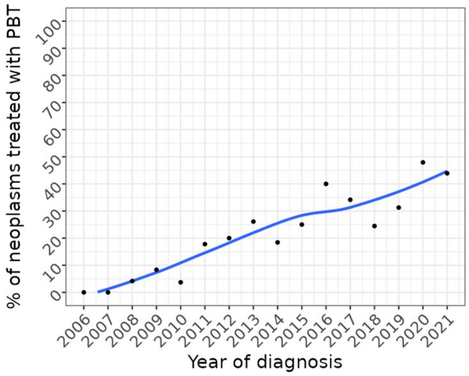


**High grade glioma**

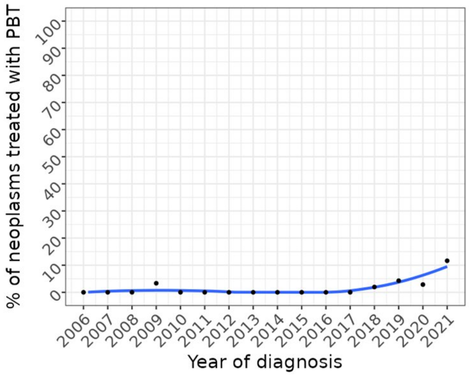


**Low grade glioma**

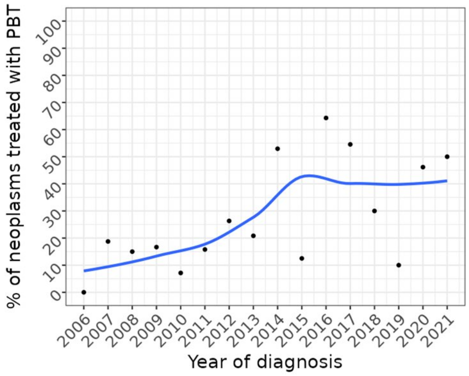


**Unknown grade glioma**

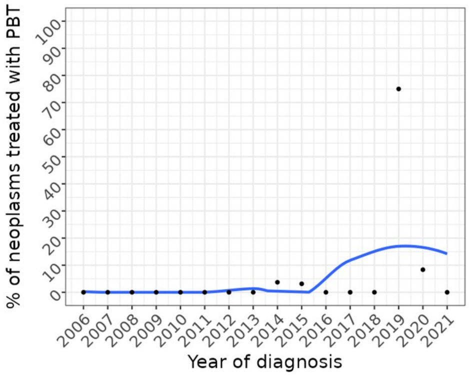


**Ewing sarcoma (except limbs)**

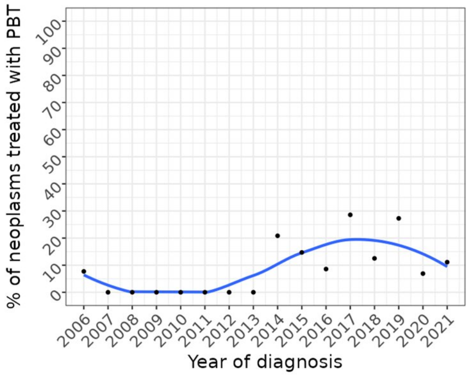


**Other malignant bone tumours**

**Rhabdomyosarcomas (except limbs)**

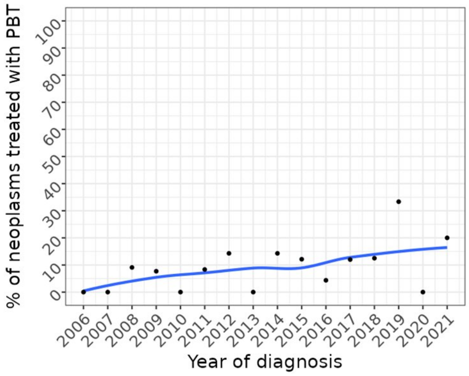


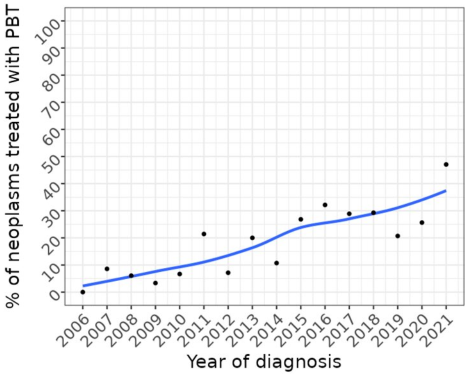


**Other malignant soft-tissue tumours and extraosseous sarcomas**

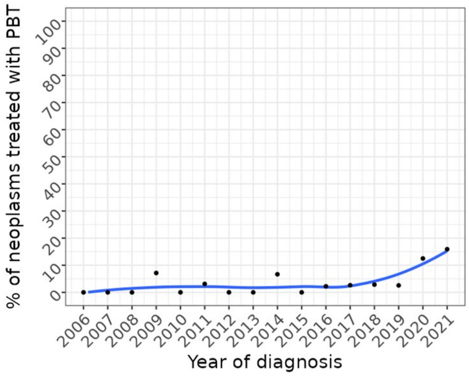


**Lymphoma**

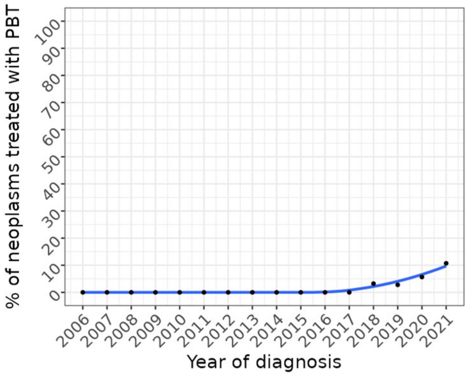


**Other tumours**

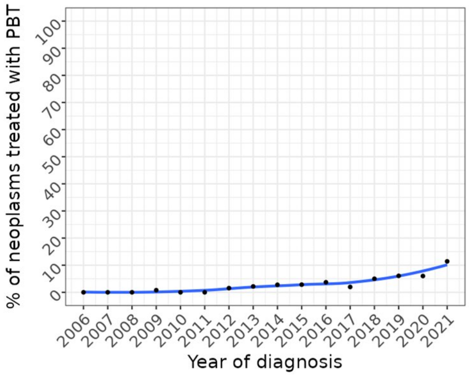


CNS: Central Nervous System

**Suppl. Figure 1. Proportion of paediatric neoplasms treated with proton beam therapy (PBT) among cases receiving external beam radiotherapy (excluding total body irradiation) in France in the period 2006-2021, according to the cancer type**

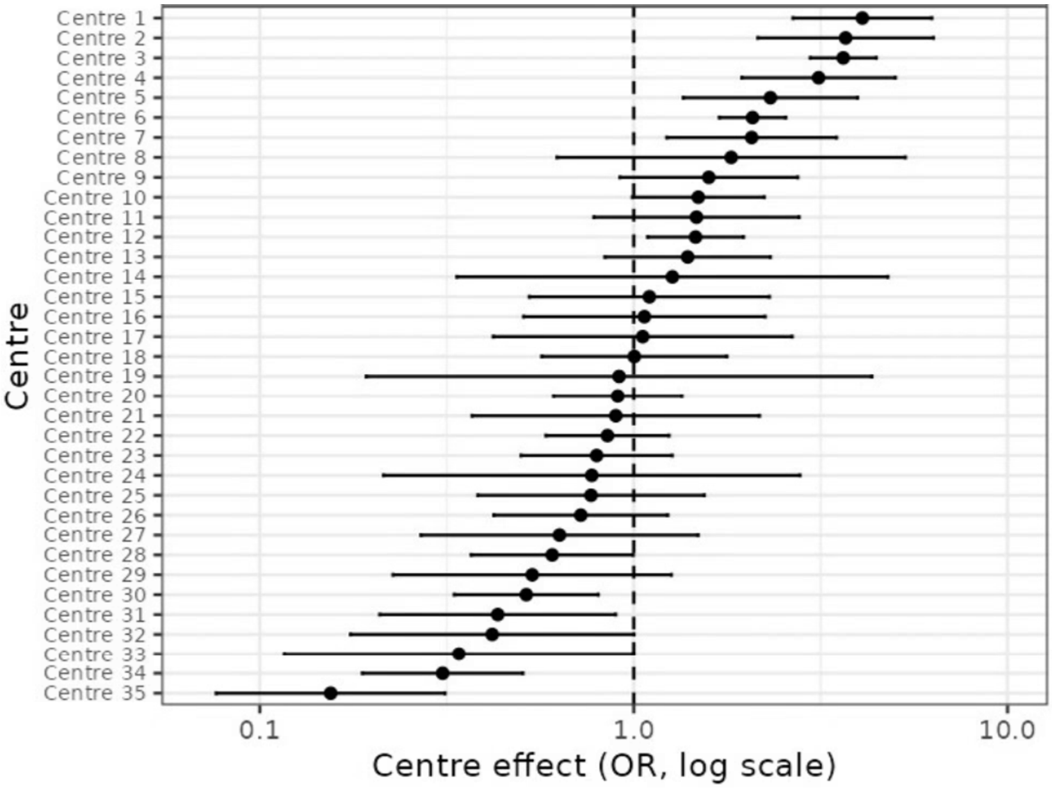


The dashed line represents the “mean effect” across all centres.

**Suppl. Figure 2. Adjusted odds-ratios and 95% confidence intervals reflecting associations between initial care centres and the probability of receiving proton beam therapy (PBT, alone or in addition to photons or electrons) versus no PBT, with adjustment for individual- and centre-level covariates**

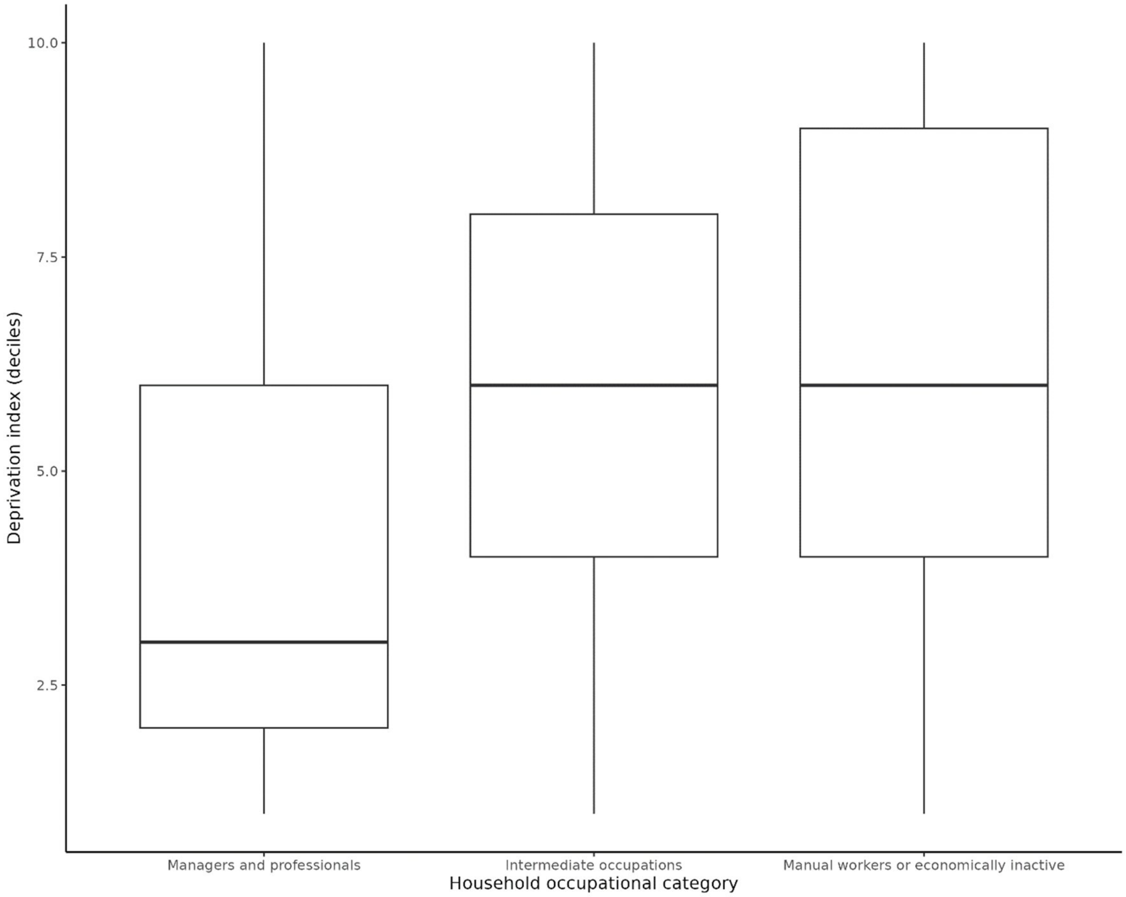


**Suppl. Figure 3. Distribution of the Deprivation Index (Fdep), in deciles, according to socioeconomic status of individual families**
